# Rationale and design of TRACE-AI: A nationwide federated study of AI-enabled detection of transthyretin amyloid cardiomyopathy across 11 US health systems

**DOI:** 10.64898/2026.12.22.26371250

**Authors:** Bruno Batinica, Evangelos K. Oikonomou, Philip M. Croon, Caitlin Malicki, David E. Lanfear, Bin Liu, Sadeer Al-Kindi, Adi Siddharth, Pavel Goriacko, Yogita Rochlani, Yuri Ahuja, Joshua M. Lampert, Ty J. Gluckman, Jenna E. Kay, Nitasha Sarswat, Jeremy Slivnick, Mandar Aras, Geoffrey H. Tison, Kenneth C. Bilchick, Derek J. Bivona, Courtnee Avery, Jerah Marie Sanchez, Richard K. Cheng, Josh Lovseth, Jennifer Hodge, John Whang, Rohan Khera, the TRACE-AI Research Network

## Abstract

**Aims:** Artificial intelligence (AI) applied to routine cardiac tests may help identify patients who warrant confirmatory testing for transthyretin amyloid cardiomyopathy (ATTR-CM). We describe the rationale and design of a nationwide study evaluating how AI-enabled electrocardiography and echocardiography may be applied for screening.

**Methods:** This retrospective cohort study will include approximately 400,000 adults aged 50–95 years across 11 United States health systems who underwent electrocardiography (ECG) and transthoracic echocardiography (TTE) within 365 days of each other during a five-year lookback. Fixed AI models will run locally, with de-identified scores and clinical data pooled centrally. The study will assess diagnostic performance in participants with radionuclide scintigraphy or disease-directed therapy, screen-positive proportions in participants not tested for amyloid, and associations of screen positivity with all-cause death and cardiovascular outcomes. Exploratory analyses will examine alternative AI model thresholds and longitudinal scores before diagnosis and after treatment.

**Discussion:** This study will provide multicentre evidence to inform prospective AI-ECG and AI-TTE screening strategies for ATTR-CM. Model discriminatory performance, potential demand for confirmatory testing, and prognostic relevance will be quantified, but screen positivity is not equivalent to prevalence among populations not tested for amyloid, and associations with outcomes cannot alone establish the clinical benefit of screening. The protocol and analysis code will be shared publicly.

## INTRODUCTION

Transthyretin amyloid cardiomyopathy (ATTR-CM) is an underdiagnosed cause of heart failure (HF), resulting from myocardial deposition of misfolded transthyretin. Although historically considered rare, ATTR-CM is now recognized as the most common form of cardiac amyloidosis (CA).^1^ It is particularly relevant in HF with preserved ejection fraction (HFpEF), where it accounts for 5–13% of cases, and among Black individuals and older adults.^2–6^ Without treatment, the disease is progressive and fatal, with a median survival of approximately three to five years after diagnosis.^7,8^

Because they may be more effective at earlier stages of the disease, ATTR disease-modifying therapies have made earlier recognition of ATTR-CM a clinical priority.^9,10^ Yet diagnosis often depends on nonspecific symptoms prompting clinical suspicion, which may result in many patients being diagnosed at an advanced stage or remaining undiagnosed.^11–13^ Radionuclide scintigraphy with bone-avid tracers offers a noninvasive alternative to biopsy but is performed only when ATTR-CM is suspected and is unsuitable for broad, unselected screening.^14–16^ A practical screening strategy may help identify patients who warrant confirmatory evaluation while limiting unnecessary testing.

Routine cardiac tests offer an opportunity to identify these patients. More than 100 million 12-lead electrocardiograms (ECGs) and 7.5 million transthoracic echocardiograms (TTEs) are performed annually in the United States.^17,18^ Artificial intelligence (AI) models applied to ECGs (AI-ECG) can identify patterns and features associated with myocardial amyloid infiltration and may support screening at scale, although their positive predictive value (PPV) is directly related to disease prevalence.^16,19–21^ AI models applied to TTEs (AI-TTE) assess complementary structural features and have shown stronger discrimination, but require more advanced data infrastructure for deployment.^16,20,22–24^ Combining these modalities may improve selection for confirmatory testing, and both modalities may identify higher-risk patients years before clinical diagnosis.^12,16,19,20^

External evaluation of individual models does not establish how AI-ECG and AI-TTE could be combined for screening applications across health systems.^16,20,23,24^ We previously developed a format-agnostic AI-ECG model and adapted PanEcho, a multitask echocardiography model, to detect ATTR-CM.^18,20^ We established the Transthyretin Amyloid Cardiomyopathy Early Detection with Artificial Intelligence (TRACE-AI) Research Network to evaluate these models across 11 US health systems using local inference and pooled de-identified data. This article describes the rationale, design, and prespecified analysis plan for a study of approximately 400,000 participants. All sites will locally apply the same fixed AI models to their own retrospective ECG and TTE data, and positive-screen thresholds have been prespecified based on prior model development and analyses.^18,20^

### Study objectives

The TRACE-AI study has three objectives.

1. Assess the retrospective diagnostic performance of AI-ECG and AI-TTE, alone and in combination, among participants tested for amyloid, defined as those with radionuclide scintigraphy or ATTR-directed therapy. We hypothesize consistent discrimination across health systems and patient groups.
2. Estimate screen-positive proportions among participants without radionuclide scintigraphy, ATTR-directed therapy, or amyloidosis diagnosis codes (the population not tested for amyloid), overall and across demographic, clinical, and site subgroups. We hypothesize that a subset will have features associated with ATTR-CM.
3. Examine associations of screen positivity with death and cardiovascular events in the population not tested for amyloid. We hypothesize higher risk of events among screen-positive participants.

Exploratory analyses will evaluate alternative thresholds and longitudinal AI scores before diagnosis and after treatment. **Table 1** summarizes the objectives, populations, outcomes, and analyses.

**Table 1.** Objectives, analytic populations, outcomes, and analyses.

| **Objective** | **Analytic population** | **Primary outcome** | **Secondary outcomes** | **Main analysis** |
|---|---|---|---|---|
| 1. Diagnostic performance | Individuals with radionuclide scintigraphy or ATTR-directed therapy before, or within 365 days after, the index date | AUROC of AI-ECG and AI-TTE for ATTR-CM | AUPRC, calibration, and sensitivity, specificity, PPV, and NPV at the prespecified threshold, for each model and for combined screening strategies | Pooled and site-level estimates with bootstrap CIs, and random-effects meta-analysis of site-level AUROCs |
| 2. Screen-positive proportion | Individuals with no radionuclide scintigraphy, ATTR-directed therapy, or amyloidosis diagnosis code before, or within 365 days after, the index date | Proportion screen-positive on AI-ECG, AI-TTE, either, and both | Screen-positive proportions by site and by demographic and clinical subgroups, and correlates of screen positivity | Proportions with Wilson 95% CIs and mixed-effects logistic regression with a site random intercept |
| 3. Outcomes | Individuals in the population not tested for amyloid, followed from the index date | Time to all-cause death | Heart failure hospitalization, cardiovascular hospitalization, death within 30 days after cardiovascular inpatient or emergency care, and the composite of all-cause death or heart failure hospitalization | Cox proportional hazards models adjusted for prespecified covariates and stratified by site |

AI-ECG, artificial intelligence model applied to electrocardiograms. AI-TTE, artificial intelligence model applied to transthoracic echocardiograms. ATTR-CM, transthyretin amyloid cardiomyopathy. AUPRC, area under the precision–recall curve. AUROC, area under the receiver operating characteristic curve. CI, confidence interval. NPV, negative predictive value. PPV, positive predictive value.

## STUDY DESIGN

### Study design and setting

The TRACE-AI study is a retrospective cohort study with federated model deployment across a network of health systems, in which AI inference occurs within each health system, and de-identified scores and clinical data are pooled at the coordinating centre (**Fig 1**). The network includes 11 health systems across nine US states and all four US Census regions (**Fig 2**, Supplementary Table S7). Sites were invited if they could identify an eligible cohort in their electronic health record (EHR) and retrieve ECG and/or TTE files for at least 100 eligible participants in the five-year lookback period. All sites apply the same cohort criteria but may contribute results from the AI-ECG model, AI-TTE model, or both models, depending on access to local archives.

**Fig 1.**
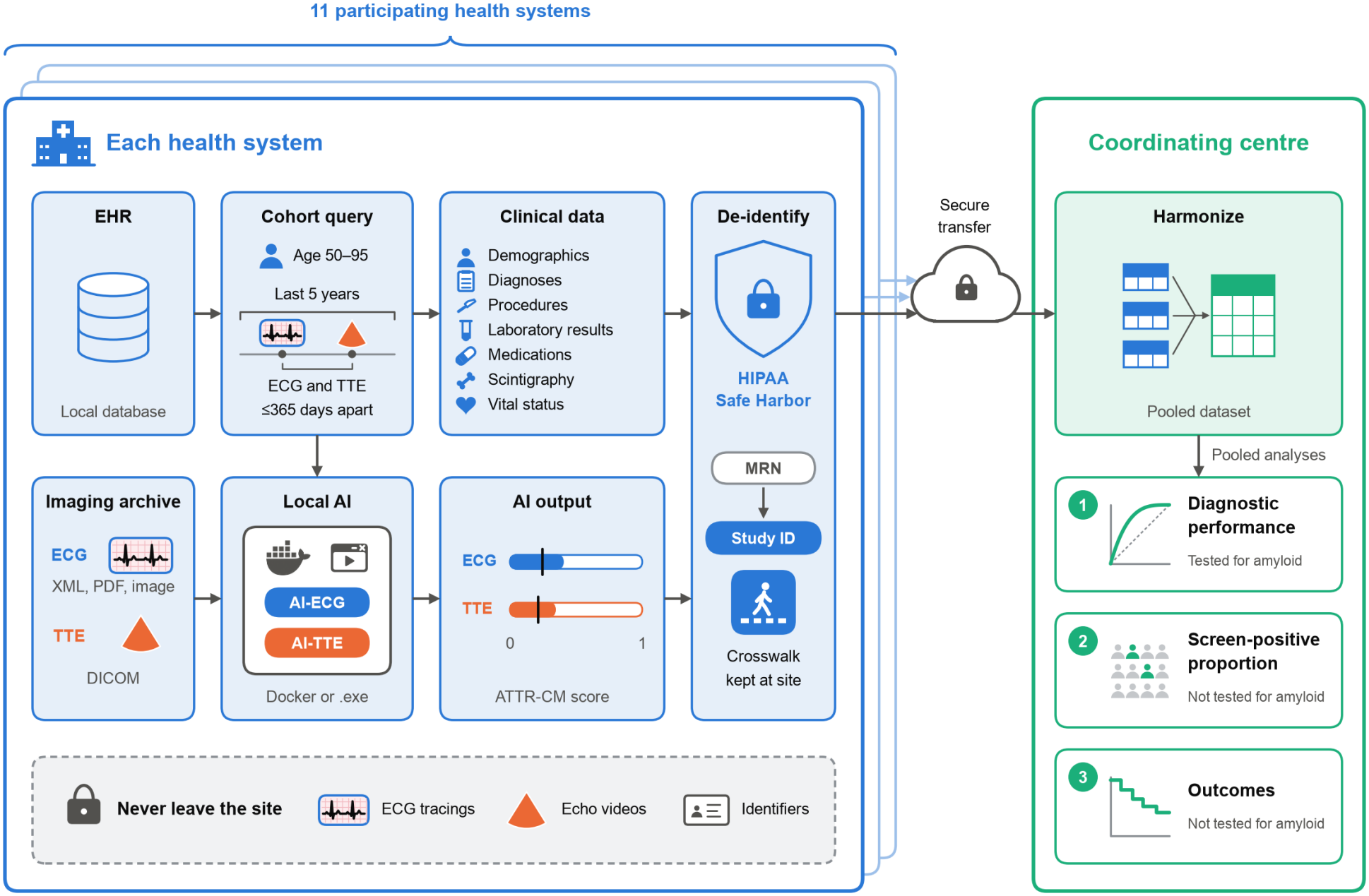
Study overview and federated architecture. Each health system identifies eligible adults, extracts clinical data, and runs AI-ECG and AI-TTE locally. De-identified scores and clinical data are transferred securely to the coordinating centre. Source images and identifiers remain at sites. DICOM, Digital Imaging and Communications in Medicine. ECG, electrocardiogram. EHR, electronic health record. HIPAA, Health Insurance Portability and Accountability Act. MRN, medical record number. TTE, transthoracic echocardiogram. Alt text: Flow diagram of local cohort identification and model inference at 11 health systems, followed by transfer of de-identified scores and clinical data for diagnostic, screen-positive, and outcome analyses.

**Fig 2.**
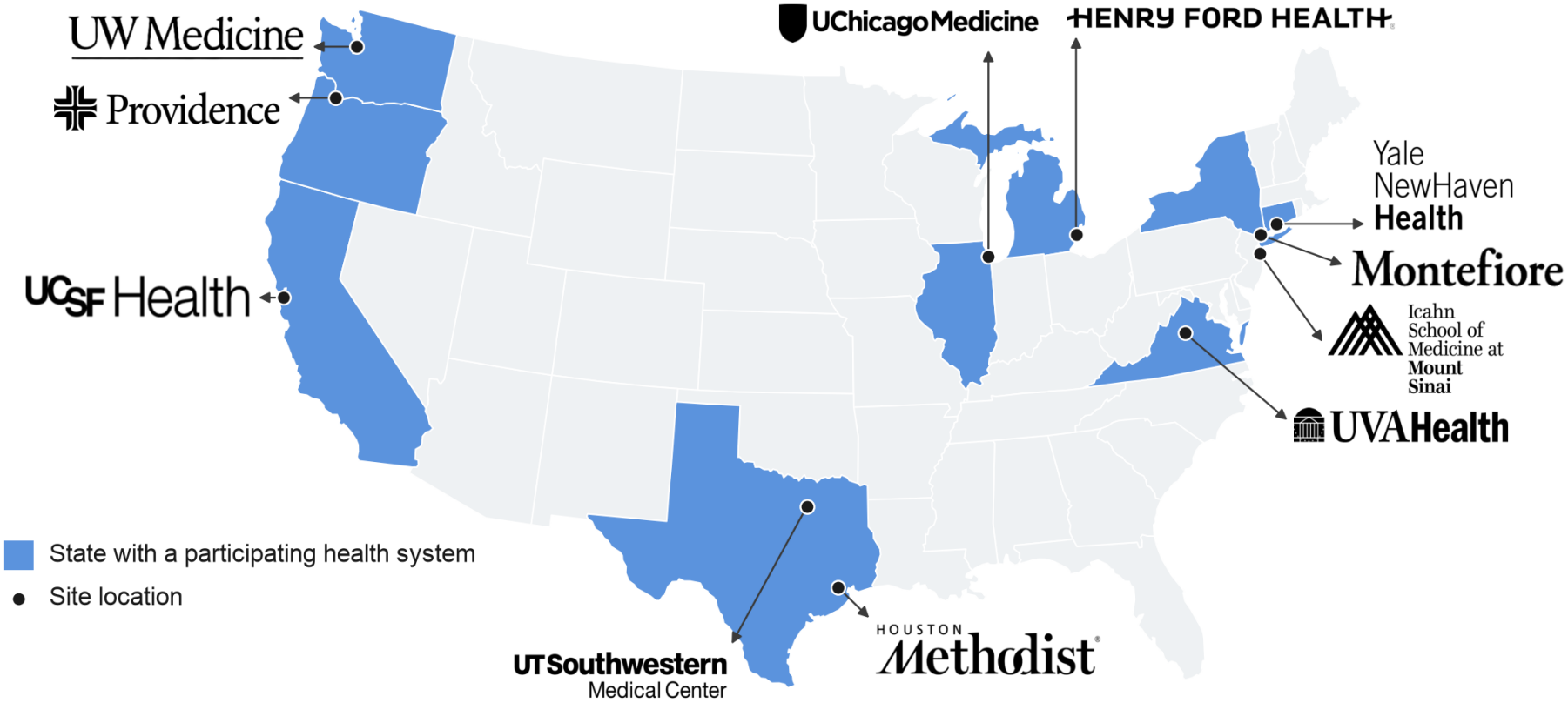
The TRACE-AI Research Network. Shading identifies states with participating health systems, and dots identify each site’s primary city. Alt text: Map showing the 11 participating health systems across nine states and all four Census regions.

### Participants

Participants must meet both inclusion criteria:

1. Age 50–95 years.
2. At least one 12-lead ECG and one TTE performed within 365 days of each other during the five years before the site’s data extraction date (**Fig 3**).

**Fig 3.**
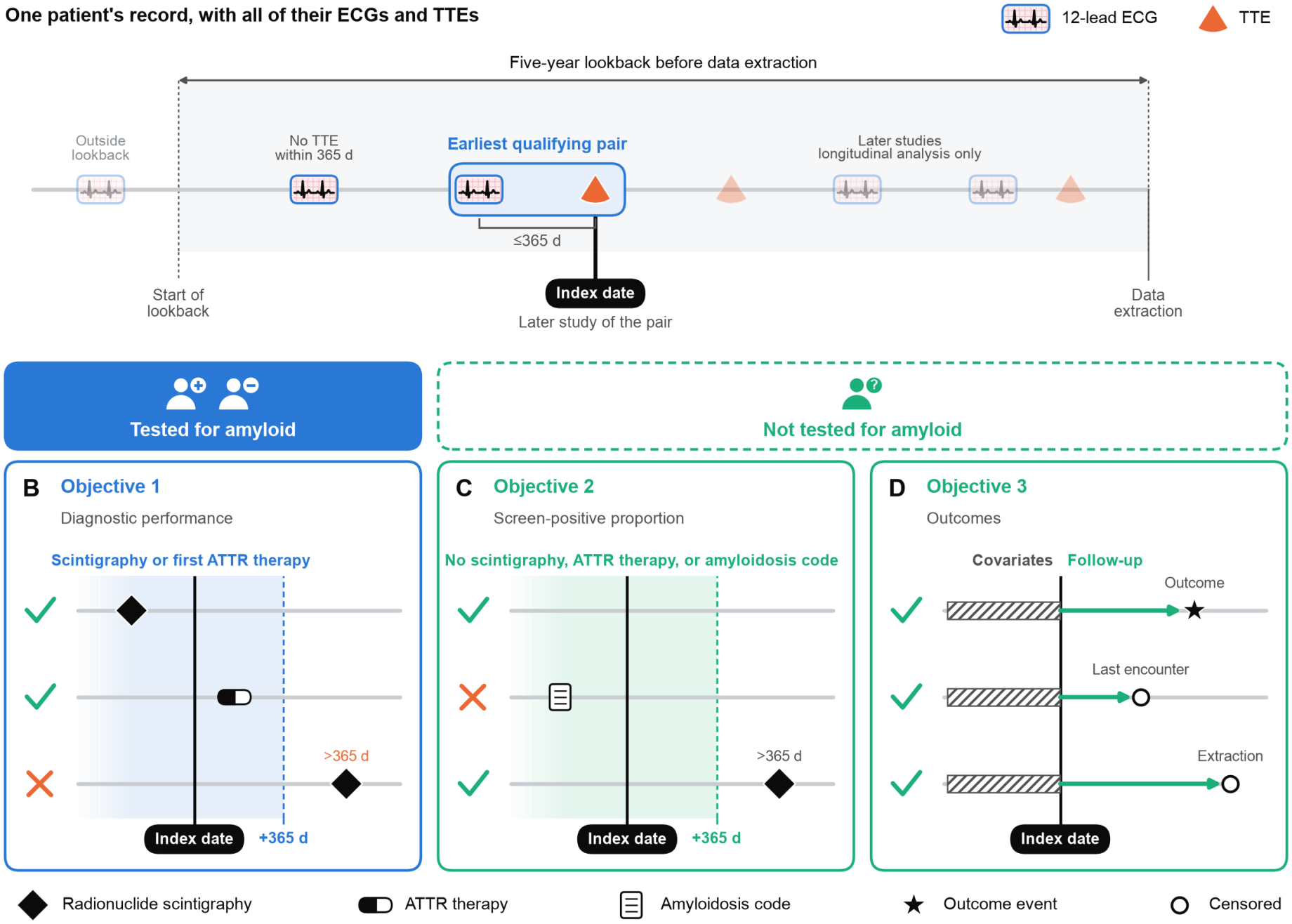
Cohort design. The earliest qualifying ECG–TTE pair defines the index studies. The index date is the date of the later study in the pair. (B) Diagnostic analyses include participants with radionuclide scintigraphy or ATTR-directed therapy before or within 365 days after index. (C) Screen-positive analyses exclude participants with radionuclide scintigraphy, ATTR-directed therapy, or an amyloidosis diagnosis code during that window. (D) Outcomes follow-up starts at index without a minimum duration, and covariates precede the index date. Check marks indicate eligibility. ECG, electrocardiogram. TTE, transthoracic echocardiogram. Alt text: Four panels illustrating selection of paired index tests and the ascertainment and follow-up windows for the three analyses.

Participants will be excluded for:

1. Opting out of research use of their health records, where the health system records this preference.
2. Missing age or sex, or missing both race and ethnicity, in the EHR.

These criteria identify adults undergoing routine cardiac evaluation while excluding younger adults, in whom ATTR-CM is uncommon.^1,7^ Site feasibility queries indicated a total of approximately 400,000 eligible participants across the TRACE-AI Research Network. The earliest qualifying ECG–TTE pair in the lookback period will be the index pair, and only these studies are required for primary inference. The index date will be the date of the later study in the pair for all analyses. It defines baseline and the start of follow-up. Sites may provide additional studies from participants with ATTR-CM for longitudinal analyses.

### AI models and index tests

The AI-ECG model was developed at Yale New Haven Health System using 28,174 ECGs from 11,291 patients, including 293 with ATTR-CM.^20^ It distinguishes ATTR-CM defined by radionuclide scintigraphy or therapy from age- and sex-matched controls. Raw signals, portable document format (PDF) exports, and scanned images are converted to standardized ECG images before inference. Preprocessing is described in Supplementary Table S9 and **Fig 4**.^20^ A single AI model is used across ECG formats.^20^ Inference takes approximately 1–10 seconds per study.

**Fig 4.**
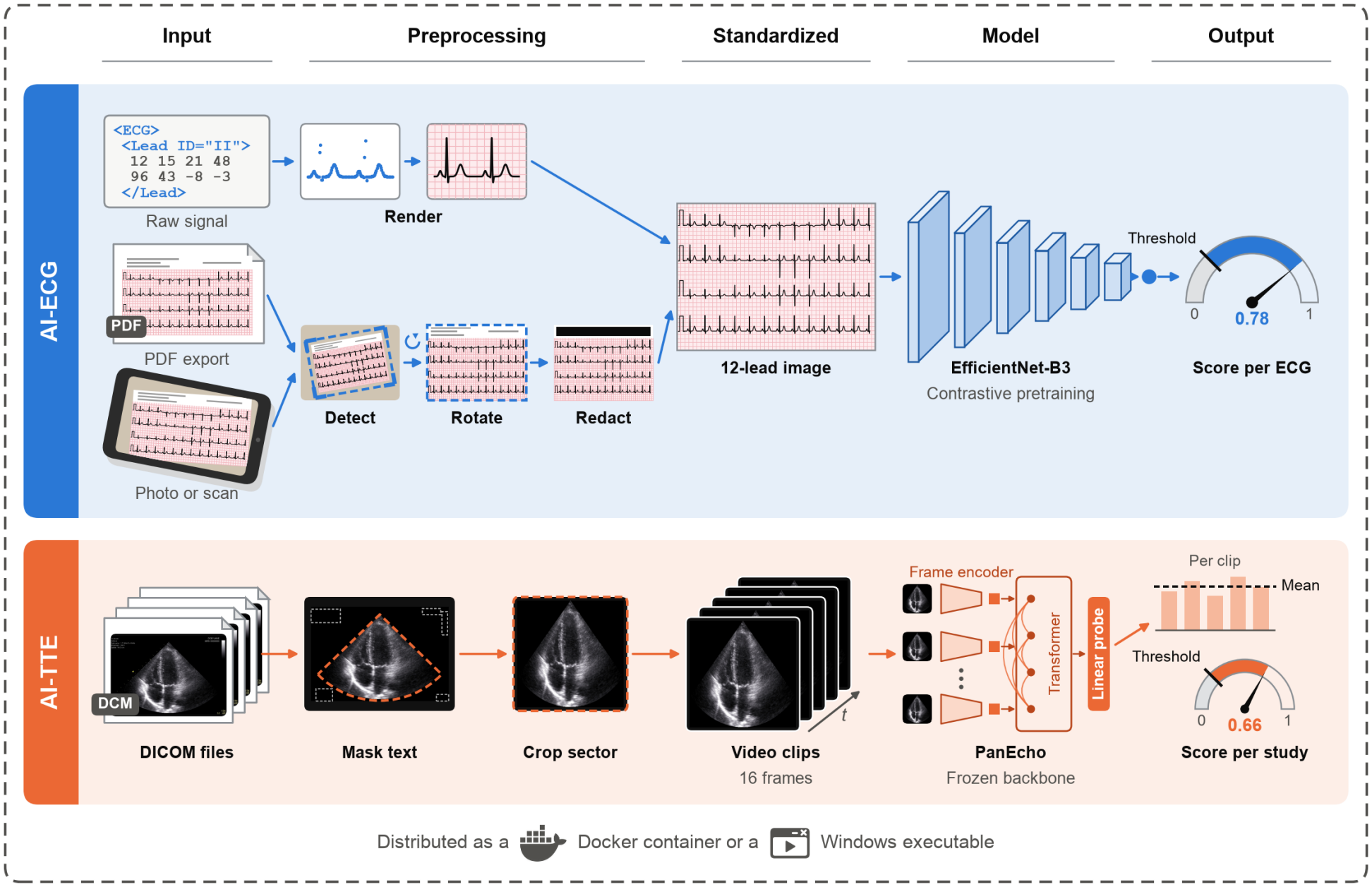
Inference pipelines. Raw ECG signals are plotted, and PDF or image tracings are detected, oriented, and stripped of identifiers before AI-ECG inference. TTE videos are masked and cropped before clips are encoded by PanEcho and scored by a linear probe. Clip scores are averaged per study. A prespecified threshold defines positivity. Images and scores are illustrative. DICOM, Digital Imaging and Communications in Medicine. ECG, electrocardiogram. PDF, Portable Document Format. TTE, transthoracic echocardiogram. Alt text: Parallel pipelines converting ECG signals or images and echocardiographic videos into model scores, with echocardiographic clip scores averaged per study.

The AI-TTE model adapts PanEcho, developed at Yale New Haven Health System using 1.2 million videos from 32,265 TTE studies.^18^ A linear probe was fine-tuned in 1,208 individuals who underwent radionuclide scintigraphy, including 245 with positive scans, to distinguish studies associated with positive and negative scans. All clips that pass automated preprocessing checks are scored, and clip scores are averaged to obtain a study-level score. Inference takes approximately 1–5 minutes per study.

Both models run locally as containerized software or executable programs, with weights fixed throughout the study and no local retraining or recalibration.^25^ Each model’s positive-screen threshold (0.246 for AI-ECG and 0.212 for AI-TTE) has been selected to align with approximately 85% specificity in internal validation sets (individuals who underwent radionuclide scintigraphy) used for model development.^20^ A score at or above the prespecified threshold will be described as a positive AI screen, rather than a confirmed ATTR-CM diagnosis. Participants included in either the training or validation set for either model at Yale New Haven Health System will be excluded to prevent data leakage.

### Data management

Sites will identify the cohort and extract clinical data using reference SQL queries, which each site will adapt to the local structure of its EHR database. Shared extracts are limited to demographics, vital status, and records matching prespecified code lists (**Supplementary Tables S1–S5**). Radionuclide scintigraphy results will be obtained separately from structured results, reports, or local registries.

Before transfer, sites will de-identify data using the Health Insurance Portability and Accountability Act (HIPAA) Safe Harbor method. Medical record numbers will be replaced with random study identifiers, and ages above 89 will be recorded as 90, while crosswalks are retained locally.^26^ Dates will be expressed as intervals relative to index studies or on a patient-specific, shifted timeline, preserving within-patient timing. ECG waveforms and images, echocardiographic videos, and identifiers will remain at the sites. Model deployment and data must pass prespecified diagnostics before inclusion in pooled analyses (**Supplementary Methods** and **Supplementary Table S6**).

### Ascertainment of ATTR-CM

ATTR-CM will be defined by positive radionuclide scintigraphy or a prescription for an ATTR-directed therapy (**Supplementary Table S8**). Radionuclide scintigraphy using technetium-99m pyrophosphate (PYP), 3,3-diphosphono-1,2-propanodicarboxylic acid (DPD), or hydroxymethylene diphosphonate (HMDP) will be classified hierarchically from the reported interpretation, visual uptake grade, or, if neither is available, heart-to-contralateral lung (H/CL) ratio.^14,27–29^ Free-text reports will be assessed using regular expressions and, if available, a locally hosted large language model, with clinician resolution of discordant classifications (**Supplementary Methods**). Equivocal scans will be excluded from the primary analysis because they are nondiagnostic and tissue confirmation is rarely available, an approach consistent with prior AI studies of ATTR-CM.^14,20,28–30^ Sensitivity analyses will classify equivocal scans as positive or negative to assess the effect of their exclusion.^31^

Non-biopsy diagnosis also requires exclusion of a monoclonal protein. Participants with immunoglobulin light chain (AL) amyloidosis codes (ICD-10-CM E85.81) or laboratory evidence of a monoclonal protein will be excluded from the population tested for amyloid. When monoclonal protein testing is unavailable, participants with positive radionuclide scintigraphy will be classified as ATTR-CM, with potential misclassification acknowledged.^14^ The date of radionuclide scintigraphy will serve as the diagnosis date.

Prescriptions for the transthyretin stabilizers tafamidis and acoramidis or the transthyretin silencer vutrisiran will also define cases, capturing participants whose confirmatory testing occurred elsewhere or is unavailable.^9,10,20,32^ Because vutrisiran is also approved for polyneuropathy of hereditary ATTR amyloidosis, a vutrisiran prescription will define a case only if the participant has a diagnosis code for heart failure, cardiomyopathy, non-neuropathic heredofamilial amyloidosis, or wild-type ATTR amyloidosis (ICD-10-CM I50, I42, I43, E85.0, or E85.82). For participants identified by prescription, the first prescription date will serve as a proxy for diagnosis and may be later than the true diagnosis date. Biopsy-based diagnoses will not be used because they are inconsistently captured in structured data and biopsy is now performed less often to establish the diagnosis.^14,15^ Amyloidosis diagnosis codes alone will not define cases because they may reflect suspicion rather than confirmed disease.^15,33^ They will instead exclude participants with suspected or diagnosed amyloidosis from the population not tested for amyloid.

### Statistical analysis

#### Analytic framework

Because most participants undergoing a routine ECG and TTE have not undergone radionuclide scintigraphy (which is generally only ordered when ATTR-CM is suspected), absence of a diagnosis does not establish the absence of disease.^11,34^ As such, the diagnostic analysis will estimate performance in participants who have been tested or treated for ATTR-CM. The screen-positive analysis will estimate how often the models flag participants who have not been tested for amyloid, indicating potential demand for confirmatory testing. The outcomes analysis will assess the prognostic relevance of a positive screen, as previously examined in AI-ECG screening for left ventricular systolic dysfunction.^35^ These analyses address complementary questions but cannot directly establish disease prevalence in participants not tested for amyloid or the clinical benefit of acting on a screen.

Analyses will use pooled de-identified individual-level data. Categorical variables will be summarized as counts and percentages, and continuous variables as medians and interquartile ranges. Diagnosis-based covariates will use codes recorded before the index date (Supplementary Table S8). Tests will be two-sided with α = 0.05. Secondary and exploratory analyses will not be adjusted for multiple comparisons and will be interpreted as hypothesis-generating. Analyses will be performed in Python.

#### Diagnostic performance

The population tested for amyloid will include participants with radionuclide scintigraphy or ATTR-directed therapy before or within 365 days after the index date. As AI scores may rise one to three years before diagnosis, limiting post-index ascertainment to 365 days reduces inclusion of studies obtained before a detectable phenotype.^12^ A sensitivity analysis will restrict cases to those first diagnosed within 365 days before or after the index date to assess the influence of longstanding disease.

For each modality, we will estimate the area under the receiver operating characteristic curve (AUROC), area under the precision–recall curve (AUPRC), sensitivity, specificity, PPV, and negative predictive value (NPV) at the prespecified threshold (Supplementary Table S9). AUROC and AUPRC 95% confidence intervals (CIs) will use 1,000 participant-level bootstrap resamples. We will report calibration plots, intercepts, and slopes, but acknowledge that neither model was trained to yield calibrated probabilities, and calibration may vary with prevalence and case mix.^20,25,36^ Site-level AUROCs will also be combined on the logit scale using random-effects meta-analysis with the Hartung–Knapp adjustment, because raw pooled AUROC favours larger sites.^37,38^

Participants with both scores will be classified as positive on both tests, positive on AI-ECG only, positive on AI-TTE only, or negative on both. We will report the number of participants and the number and proportion with ATTR-CM in each category to assess the additional information provided by the second modality. Sensitivity, specificity, PPV, and NPV will also be reported for strategies defining a positive screen as either test positive or both tests positive.

Selective referral for radionuclide scintigraphy introduces verification and spectrum bias. Features detected by the models may also prompt clinical testing, which can bias sensitivity and specificity.^39^ The population tested for amyloid may also be enriched for advanced ATTR-CM and phenotypic mimics, limiting transportability to screening populations.^40^ We will assess these limitations in two ways. First, cases will be compared with five age- and sex-matched controls not tested for amyloid per case within each site. These estimates will supplement, rather than correct, estimates in the population tested for amyloid because case-control sampling may overstate performance.^41^ Second, performance will be examined across the prespecified demographic and clinical subgroups.

#### Screen-positive proportion

The population not tested for amyloid will include participants with no radionuclide scintigraphy, ATTR-directed therapy, or amyloidosis diagnosis code before or within 365 days after the index date. Participants first tested for amyloid more than 365 days after the index date will be part of this population not tested for amyloid if otherwise eligible. Participants observed for less than 365 days after the index date will be classified from the available data. We will estimate the proportions positive on each modality with Wilson 95% CIs and, among participants with both scores, on either and on both. Correlates of screen positivity will be examined using mixed-effects logistic regression with a site random intercept and fixed effects for age group, sex, race, ethnicity, hypertension, type 2 diabetes mellitus, chronic kidney disease, and heart failure.

#### Outcomes

Outcome analyses will be restricted to the population not tested for amyloid. Follow-up will begin at the index date (the date of the later study of the index pair) and end at the outcome, death, last recorded healthcare encounter, or data extraction, whichever occurs first. The last encounter will be identified from the latest diagnosis, procedure, laboratory result, medication order, or death in the extract. All-cause death will be the primary outcome. Secondary outcomes will include heart failure hospitalization, cardiovascular hospitalization, death within 30 days after cardiovascular inpatient or emergency care, and all-cause death or heart failure hospitalization (**Supplementary Table S8**). ATTR-CM first identified by radionuclide scintigraphy or ATTR-directed therapy more than 365 days after the index date will be an exploratory outcome, with follow-up for this outcome beginning 365 days after the index date because the definition of the population not tested for amyloid excludes earlier identification.

Hospitalizations will require a qualifying primary diagnosis for an inpatient encounter. Deaths will use EHR-recorded dates. The 30-day death measure is an encounter-based proxy for cardiovascular death, because information about the cause of death is largely unavailable.

Associations will be estimated using Cox proportional hazards models stratified by site and adjusted for age, sex, race, ethnicity, hypertension, type 2 diabetes mellitus, chronic kidney disease, ischaemic heart disease, stroke, and heart failure. Each modality’s primary exposure will be a positive screen at its prespecified threshold, assessed among participants with an available score. Scores will also be modelled continuously using restricted cubic splines. Joint screening categories will use participants negative on both tests as the reference. In sensitivity analyses, nonfatal outcomes will be analysed with death as a competing event using Fine–Gray models.

#### Operating thresholds and screening strategies

Threshold selection balances case detection against confirmatory testing demand and depends on disease prevalence and local radionuclide scintigraphy capacity.^21^ We will report sensitivity, specificity, PPV, and NPV across score thresholds in the population tested for amyloid. The reciprocal of PPV will describe radionuclide scintigraphy studies per case detected within that selected population and will not be assumed to represent yield in participants not tested for amyloid. Screen-positive proportions in the population not tested for amyloid will estimate potential testing demand. We will compare single-modality strategies with either-test-positive and both-tests-positive strategies and explore deprioritizing radionuclide scintigraphy when both tests are negative. The both-tests-positive strategy also represents sequential screening, in which AI-TTE is applied after a positive AI-ECG, and the demand for echocardiography and radionuclide scintigraphy will be compared across strategies. At the prespecified and lower thresholds, we will report the proportion negative on both tests and the NPV in the population tested for amyloid. We will also describe between-site variation in score thresholds that yield a fixed sensitivity or specificity.

#### Longitudinal AI scores

At sites providing additional ECGs and TTEs, we will report the median interval, with interquartile range, from the earliest available positive study to diagnosis, overall and by modality. Linear mixed-effects models with participant-level random intercepts and slopes, adjusted for age and sex, will describe scores relative to diagnosis and treatment initiation.^12^ Clinically driven test timing will limit interpretation. The earliest available study may already be positive, so the observed interval cannot determine when the phenotype first became detectable.

#### Subgroup analyses

Analyses for all objectives will be repeated by age group (50–64, 65–74, and ≥75 years), sex, race and ethnicity, presence of heart failure, and site.^25^

#### Missing data

Missing modalities, whether due to site participation or failed inference, will not be imputed. Diagnosis-based covariates will be considered absent when no code is recorded. Participants with missing demographics will be excluded, and covariates will not be imputed.

### Sample size

The TRACE-AI study is descriptive, and no formal sample size calculation has been performed. To illustrate the expected precision, if approximately 3,000 participants have radionuclide scintigraphy results or are on treatment and 20% have ATTR-CM, an AUROC of 0.80 would be estimated with a 95% CI half-width of about 0.02, widening to about 0.08 at each site, assuming 50 cases and 200 negative studies.^42^ Among approximately 395,000 participants not tested for amyloid, a screen-positive proportion of 5% would be estimated to within 0.07 percentage points, and to within 0.6 percentage points in each subgroup of 5,000 participants.

### Reporting

Results will be reported according to the RECORD statement for studies using routinely collected health data, the STARD-AI guideline for diagnostic accuracy studies, and the TRIPOD+AI statement for prediction models.^43–45^

### Ethics and consent

On 28 January 2025, the Yale University institutional review board determined the study exempt under Common Rule category 4(iii) (protocol 2000039184), with a waiver of HIPAA authorization for medical record review. The study involves no patient contact and does not require individual consent. Each site obtained local approval or exemption before data extraction. Confidentiality protections include local inference, de-identification before transfer, retention of crosswalks at sites, and aggregate reporting. Research AI outputs will not be returned to clinicians or used in care. Confidentiality breaches and unanticipated problems will be reported to the relevant institutional review board and coordinating centre within five days and reviewed by the steering committee.

### Study status and timeline

The study timeline is shown in **Table 2**. Local cohort creation and inference are under way. Data collection will end on 31 January 2027, with harmonization and analysis planned for February– April 2027 and dissemination in the second half of 2027. The public repository will maintain the protocol, dated amendments with their rationale, and study code (https://github.com/CarDS-Yale/trace-ai-network).

**Table 2.** Study timeline.

| **Phase** | **Lead** | **Dates** |
|---|---|---|
| Yale institutional review board determination | Coordinating centre | January 2025 |
| Site recruitment, agreements, and local institutional review board approvals | Participating sites | July 2025 to March 2026 |
| Cohort creation and data extraction | Participating sites | January 2026 to January 2027 |
| Local AI-ECG and AI-TTE inference | Participating sites | April 2026 to January 2027 |
| Data collection complete | Participating sites | 31 January 2027 |
| Harmonization and pooled analysis | Coordinating centre | February to April 2027 |
| Dissemination | Coordinating centre | July to December 2027 |

All sites follow the same schedule. AI-ECG, artificial intelligence model applied to electrocardiograms. AI-TTE, artificial intelligence model applied to transthoracic echocardiograms.

## DISCUSSION

The TRACE-AI study will inform ATTR-CM screening strategies by evaluating AI-ECG and AI-TTE models on routine studies across 11 health systems within the TRACE-AI Research Network. Diagnostic performance, screen-positive proportions, and outcome associations will be examined. The findings will help inform which modalities and thresholds to test in prospective clinical studies and estimate confirmatory testing requirements.

The federated study design combines local computation, as used in Observational Health Data Sciences and Informatics, with pooled de-identified data, as in the National COVID Cohort Collaborative.^46,47^ This permits joint-modality and time-to-event analyses while retaining source images on site. Fixed models, prespecified analyses, and public protocol and code sharing will support reproducibility.

Diagnostic performance will be estimated in a clinically selected population and remains subject to verification and spectrum bias despite sensitivity analyses.^39,40^ Positive AI screens in participants not tested for amyloid will not confirm ATTR-CM. Incomplete monoclonal protein testing may also allow AL amyloidosis to be misclassified as ATTR-CM. Associations with outcomes may reflect other cardiovascular disease or residual confounding by comorbidity and frailty, rather than undiagnosed ATTR-CM alone.^48^ EHR data may miss testing, care, and deaths outside participating systems, so some participants tested for amyloid may be classified as not tested and absolute risks may be underestimated. Requiring both an ECG and a TTE also limits generalizability to populations screened with ECG alone. The TRACE-AI study will inform screening design, but whether acting on these results improves diagnosis or clinical outcomes requires prospective evaluation.^20^

## Data Availability

This protocol reports no participant-level results. Individual-level data are governed by network data use agreements and cannot be shared publicly. Access requests may be directed to the Cardiovascular Data Science Lab at Yale School of Medicine and considered within those agreements. The protocol and harmonization and analytic code will be publicly available at https://github.com/CarDS-Yale/trace-ai-network.

## ACKNOWLEDGEMENTS

The members of the TRACE-AI Research Network who contributed at each health system are listed in the Supplementary material. During the preparation of this manuscript, the authors used AI tools to assist with editing the text, preparing the figures, and checking the manuscript for internal consistency. The authors reviewed and edited all content and take full responsibility for the manuscript.

## AUTHOR CONTRIBUTIONS

B.B. contributed to conceptualization, methodology, software, data curation, visualization, and writing of the original draft. R.K. contributed to conceptualization, methodology, funding acquisition, supervision, and review and editing of the manuscript. E.K.O. and P.M.C. contributed to methodology, software, and review and editing of the manuscript. C.M. contributed to project administration and review and editing of the manuscript. D.E.L., B.L., S.A.-K., A.S., P.G., Y.R., Y.A., J.M.L., T.J.G., J.E.K., N.S., J.S., M.A., G.H.T., K.C.B., D.J.B., C.A., J.M.S., R.K.C., and J.L. contributed to investigation, resources, and data curation at their health systems and to review and editing of the manuscript. J.H. and J.W. contributed to review and editing of the manuscript. All authors approved the final version and agree to be accountable for the work.

