## Supplementary Material for "Rationale and design of TRACE-AI: A nationwide federated study of AI-enabled detection of transthyretin amyloid cardiomyopathy across 11 US health systems"

### Supplementary material for the TRACE-AI study

#### SUPPLEMENTARY METHODS

##### *Cohort identification and data extraction*

Sites identify the cohort and extract the data with two reference SQL queries, which each site adapts to its local table structures and to its own lists of ECG and TTE order types. Because the queries refer to proprietary database structures, they are summarized below in pseudocode. The first query identifies the cohort and searches the records of each participant, and the second exports the results. Index pair selection, the exclusion of participants with missing demographics, the restriction to the requested codes, and de-identification are performed at the site before transfer.

```
Cohort identification (query A)
  R     <- date the query is run
  START <- R minus 5 years, END <- R minus 1 day
  FOR each patient P who has not opted out of the research use of their records
      E <- 12-lead ECGs of P with a result, ordered between START and END at age 50 to 95 years
      T <- TTEs of P with a result, ordered between START and END within 365 days of an ECG in E
      IF T is not empty THEN add P to the cohort
  END FOR

Data extraction (query A)
  FOR each patient P in the cohort
      Keep date of birth, date of death, sex, race, ethnicity, and research opt-out status
      Keep the eligible ECGs and TTEs and their dates
      Search all encounters, diagnoses, procedures, laboratory results, and medications of P
  END FOR

Export and preparation of the shared files (query B and local scripts)
  Export each table as a tab-delimited file
  Index pair <- earliest ECG and TTE of P within 365 days of each other
  Index date <- date of the later study of the index pair
  Exclude P if age or sex is missing, or if both race and ethnicity are missing
  Keep only diagnoses, procedures, laboratory results, and medications in Tables S2 to S5
  Add radionuclide scintigraphy results from structured results, imaging reports, or local registries
  Replace medical record numbers with study identifiers and keep the crosswalk at the site
  Record ages above 89 years as 90 and convert dates to intervals or shifted dates
  Upload the de-identified files to the secure study storage
```

##### *Classification of radionuclide scintigraphy reports*

Sites provide radionuclide scintigraphy results as structured fields, free-text reports, or both. Where a site records a structured interpretation, it is used directly. Free-text reports are classified with a hierarchical rule. First, the impression is searched for an explicit interpretation. Reports stating that the study is suggestive of, consistent with, or diagnostic of ATTR-CM are classified as positive, reports stating that it is not suggestive of or negative for ATTR-CM are classified as negative, and reports describing the study as equivocal are classified as equivocal. Second, if no interpretation is stated, the visual grade of myocardial uptake relative to rib uptake is used, with grade 2 or 3 classified as positive, grade 1 as equivocal, and grade 0 as negative.[1] Third, only if neither an interpretation nor a grade is reported, the heart-to-contralateral lung (H/CL) ratio is used, with a ratio of 1.5 or higher classified as positive, 1.0 to less than 1.5 as equivocal, and less than 1.0 as negative. A ratio of 1.5 or higher is the consensus criterion for PYP imaging at 1 hour, and applying it without a reported interpretation or grade is a pragmatic choice, because consensus criteria do not support a diagnosis from the ratio alone.[2]

Each element (the interpretation, the visual grade, and the H/CL ratio) is extracted by two independent methods, regular expressions and a locally hosted large language model (Qwen 3.6-27B). Large language models can extract structured elements from echocardiography reports with high accuracy, but their outputs are not assumed to be correct without verification.[3] Reports in which the two methods disagree, or in which no element can be extracted, are reviewed by a clinician, who assigns the final classification. For the diagnostic performance objective, ATTR-CM status is assigned from radionuclide scintigraphy studies and prescriptions before, or at most 365 days after, the index date. When a participant has more than one radionuclide scintigraphy study in this window, a positive study takes precedence over an equivocal study, and an equivocal study over a negative one, and the date of the first positive study defines the date of diagnosis.

The regular expressions below illustrate the patterns applied to the lowercased report text. Negative interpretations are tested before positive ones, so that negated phrases such as “not consistent with” are not classified as positive. The patterns will be refined on a sample of reports from each site before the final classification.

```
Interpretation, searched in the impression with negative patterns tested first
  Negative
    not\s+(strongly\s+)?(suggestive|consistent|diagnostic)\s+(of|with|for)
    negative\s+for\b.{0,40}\b(amyloid|attr|ttr)
    no\s+(abnormal\s+)?myocardial\s+(uptake|activity)
  Equivocal
    equivocal|indeterminate|borderline|probably\s+(positive|negative)
  Positive
    (strongly\s+)?suggestive\s+of\b.{0,40}\b(amyloid|attr|ttr)
    (consistent\s+with|diagnostic\s+(of|for)|positive\s+for)\b.{0,40}\b(amyloid|attr|ttr)

Visual grade, searched in the findings and then the impression, with the highest grade kept
    (perugini|asnc|visual)?\s*grade\s*([0-3])\b

Heart-to-contralateral lung ratio, with the 1-hour value kept if several are reported
    (h\s*/\s*cl|heart[\s-]to[\s-]contralateral)[a-z\s]*?(of|=|is)?\s*([0-9]+\.[0-9]+)
```

The large language model receives each report with the prompt below, with the temperature set to zero, and returns the three elements in a fixed format. The example report is synthetic.

```
System
You extract findings from cardiac amyloid radionuclide imaging (CARI) reports. Use only what the
report states and do not infer missing values. Return valid JSON only.

User
Read the report below and return a JSON object with the following fields.
  interpretation   The reader's overall conclusion about transthyretin cardiac amyloidosis, one of
                   "positive", "negative", "equivocal", or "not stated"
  visual_grade     The highest visual grade of myocardial uptake relative to rib (0, 1, 2, or 3),
                   or null if no grade is reported
  hcl_ratio        The heart-to-contralateral lung ratio as a number, using the 1-hour value if more
                   than one is reported, or null if no ratio is reported
  evidence         For each field, the sentence of the report that supports it, or null

<report>
FINDINGS. Planar and SPECT images were acquired 1 hour after injection of Tc-99m pyrophosphate.
There is diffuse myocardial uptake greater than rib uptake, grade 3. The heart-to-contralateral
lung ratio is 1.72.
IMPRESSION. Findings are strongly suggestive of transthyretin cardiac amyloidosis.
</report>
```

The requested output for the example report is shown below.

```
{
  "interpretation": "positive",
  "visual_grade": 3,
  "hcl_ratio": 1.72,
  "evidence": {
    "interpretation": "Findings are strongly suggestive of transthyretin cardiac amyloidosis.",
    "visual_grade": "There is diffuse myocardial uptake greater than rib uptake, grade 3.",
    "hcl_ratio": "The heart-to-contralateral lung ratio is 1.72."
  }
}
```

##### ***Identification of a monoclonal protein***

Sites provide the results of the monoclonal protein tests in **Table S4** as they are stored locally. Result formats differ between sites and include qualitative results, numeric values, and free-text interpretations. A monoclonal protein is considered present when any serum or urine electrophoresis or immunofixation result reports a monoclonal protein, or when the serum free light chain ratio is outside the reference range of the reporting laboratory. Free-text results are classified with keyword searches, and results that cannot be classified are reviewed by a clinician. The availability of these tests is reported for each site.

##### ***Deployment of the AI models at each site***

Each site names an analyst with access to the Epic Clarity database or an equivalent research data warehouse, who adapts and runs the cohort queries and identifies how radionuclide scintigraphy is performed and stored locally so that its results can be extracted. Before transfer, the analyst reviews the extracted records of approximately five participants against the source record, confirms that the output files follow the data specification (**Tables S1–S5**), and de-identifies the files by the HIPAA Safe Harbor method, keeping the crosswalk between medical record numbers and study identifiers at the site.

For each modality, the coordinating centre and site technical team plan deployment around local computing resources and storage formats. Models are supplied as a Docker image or standalone executable with site-specific instructions. AI-ECG accepts raw signals, PDF exports, and images. AI-TTE accepts DICOM files, with other formats discussed before deployment. TTE files with fewer than 11 frames are not scored. Sites complete the checks in **Table S6** before the full run. After inference, sites and the coordinating centre assess scoring completeness and review score distributions in participants with known ATTR-CM. Performance concerns prompt technical review rather than exclusion for low discrimination alone.

Sites upload a spreadsheet with one score per ECG and one score per TTE clip, linked to the study identifiers from cohort creation, together with the de-identified clinical data, to a secure Amazon Web Services S3 storage bucket using credentials issued by the coordinating centre. Clip-level TTE scores are averaged to study-level scores at the coordinating centre.

##### *Site diagnostics*

Sites first preprocess five local ECGs and five local echocardiograms and review the cropped ECG images and preprocessed echocardiographic videos to confirm that they were extracted correctly from the local storage format. The coordinating centre then provides five de-identified studies in each site's local format, with reference outputs, to confirm that the models run correctly at the site. Because AI-TTE inference takes longer, sites first run the full pipeline on individuals who underwent radionuclide scintigraphy, so large deviations from expected performance can be investigated prior to full-cohort inference.

Phenotypic data are assessed using checks based on a harmonized data quality framework for electronic health record data, which groups checks into conformance, completeness, and plausibility, and underpins data quality tools used by large observational data consortia.[4,5] Because sites extract a prespecified set of variables rather than full health records, the checks are limited to these variables (**Table S6**). Sites first review the extracted records of approximately five participants against the source record. The harmonized data are then checked at the coordinating centre for valid formats and codes, missing or unlinked records, implausible values, temporal gaps, and large differences between sites. Problems identified by either set of checks are resolved with the site, and a site or modality that does not pass is excluded from the pooled analysis until the problem is resolved.

#### SUPPLEMENTARY TABLES

**Table S1. Demographic and study variables requested from each site.**

| Variable | Use in the study |
| --- | --- |
| Research opt-out status | Exclusion of individuals who have opted out of the research use of their health records |
| Date of birth and date of death | Age at each study, vital status, and follow-up |
| Sex, race, and ethnicity | Eligibility, covariates, and subgroup analyses |
| Dates of the eligible ECG and TTE, and age at each | Identification of the index pair and the index date |

Ages above 89 years are recorded as 90. Dates are transferred as intervals from the index studies or on a patient-specific shifted timeline. ECG, electrocardiogram. TTE, transthoracic echocardiogram.

**Table S2. Diagnosis code lists (ICD-10-CM).**

| Condition | ICD-10-CM codes |
| --- | --- |
| Hypertension | I10, I11, I12, I13, O10, O11 |
| Diabetes mellitus | E10, E11, E13, O24 |
| Heart failure | I11.0, I13.0, I13.2, I50 |
| Peripheral arterial disease | I70.2, I73.9, I74.2, I74.3, I74.4 |
| Ischaemic heart disease | I20, I21, I22, I23, I24, I25, Z95.1, Z95.5 |
| Stroke | I61, I62, I63, I64, I69.3, I69.4 |
| Chronic kidney disease | I12, I13, N18, Z49 |
| Cardiomyopathy | I42, I43 |
| Hypertrophic cardiomyopathy | I42.1, I42.2 |
| Amyloidosis, any | E85 |
| Non-neuropathic heredofamilial amyloidosis | E85.0 |
| Neuropathic heredofamilial amyloidosis | E85.1 |
| Heredofamilial amyloidosis, unspecified | E85.2 |
| Secondary systemic amyloidosis | E85.3 |
| Organ-limited amyloidosis | E85.4 |
| Other amyloidosis | E85.8 |
| Light chain (AL) amyloidosis | E85.81 |

| Condition | ICD-10-CM codes |
| --- | --- |
| Wild-type transthyretin-related (ATTR) amyloidosis | E85.82 |
| Amyloidosis, unspecified | E85.9 |

Sites search all recorded diagnoses and share those with codes in this table, which define the prespecified covariates, exclusions, and outcomes. Each code includes all of its subcodes. Type 2 diabetes mellitus is defined by E11. For each diagnosis, sites provide the code, the date, the care setting (outpatient, inpatient, emergency department, or observation), and whether it was the primary diagnosis of the encounter. Outcome definitions are given in Supplementary Table S8. I64 and I69.4 are ICD-10 codes without an ICD-10-CM equivalent and are retained only because they were on the data request. ICD-10-CM, International Classification of Diseases, Tenth Revision, Clinical Modification.

**Table S3. Procedure code lists (CPT and HCPCS).**

| Procedure | CPT and HCPCS codes |
| --- | --- |
| Pacemaker implantation | 33206, 33207, 33208, 33212, 33213, 33221, 33274 |
| Atrial fibrillation or flutter ablation | 93653, 93655, 93656 |
| Implantable cardioverter-defibrillator implantation | 33230, 33231, 33240, 33249, 33270, 33271 |
| Coronary angiography | 93454, 93455, 93456, 93457, 93458, 93459, 93460, 93461, 93571, 93572, 92978, 92979, 0523T, G0278 |
| Percutaneous coronary intervention | 92920, 92921, 92924, 92925, 92928, 92929, 92933, 92934, 92937, 92938, 92941, 92943, 92944, 92972, 92973, 92974, 92975, 92997, 92998 |
| Coronary artery bypass grafting | 33510, 33511, 33512, 33513, 33514, 33516, 33533, 33534, 33535, 33536 |
| Ventricular assist device implantation | 33967, 33970, 33973, 33975, 33976, 33979, 33990, 33991, 33995 |
| Artificial heart implantation | 33927 |
| Heart transplantation | 33930, 33933, 33935, 33940, 33944, 33945 |
| Echocardiography | 93306, 93307, 93308, 93312, 93313, 93314, 93318, 93319, 93320, 93321, 93325, 93350, 93351, 93352, 93355, 76376, 76377, A9700, C8923, C8924, C8925, C8927, C8928, C8929, C8930 |
| Ambulatory electrocardiography | 93224, 93225, 93226, 93227, 93241, 93242, 93243, 93244, 93245, 93246, 93247, 93248, 93268, 93270, 93271, 93272, 93298, 0937T, 0938T, 0939T, 0940T |
| Electrocardiography | 93000, 93005, 93010, 93015, 93016, 93017, 93018, 93040, 93041, 93042 |

| **Procedure** | **CPT and HCPCS codes** |
| --- | --- |
| Radiopharmaceutical localization imaging, used for radionuclide scintigraphy | 78800, 78803, 78830 |
| Endomyocardial biopsy | 93505 |

Sites search all recorded procedures and share those with codes in this table. CPT, Current Procedural Terminology. HCPCS, Healthcare Common Procedure Coding System.

**Table S4. Laboratory tests.**

| **Panel** | **Tests** |
| --- | --- |
| Complete blood count | Red blood cell count, haemoglobin, red cell indices (MCV, MCH, and MCHC), platelets, and white blood cell count with differential (neutrophils, lymphocytes, monocytes, eosinophils, and basophils) |
| Metabolic panel | Glucose, calcium, sodium, potassium, chloride, bicarbonate, blood urea nitrogen, creatinine, estimated glomerular filtration rate, and urine albumin-to-creatinine ratio |
| Thyroid function | TSH, T3, and T4 |
| Glycaemic control | Haemoglobin A1c |
| Lipids | LDL cholesterol, HDL cholesterol, total cholesterol, and triglycerides |
| Liver function | AST, ALT, GGT, alkaline phosphatase, bilirubin, albumin, and total protein |
| Inflammatory markers | C-reactive protein and erythrocyte sedimentation rate |
| Cardiac biomarkers | NT-proBNP, high-sensitivity troponin T and I, and conventional troponin T and I |
| Monoclonal protein testing | Serum free light chains and free light chain ratio, immunofixation electrophoresis, and serum and urine protein electrophoresis |

For each result, sites provide the date, the LOINC code where available, the component name, the numeric value, and the unit. ALT, alanine aminotransferase. AST, aspartate aminotransferase. GGT, gamma-glutamyl transferase. HDL, high-density lipoprotein. LDL, low-density lipoprotein. LOINC, Logical Observation Identifiers Names and Codes. MCH, mean corpuscular haemoglobin. MCHC, mean corpuscular haemoglobin concentration. MCV, mean corpuscular volume. NT-proBNP, N-terminal pro-B-type natriuretic peptide. T3, triiodothyronine. T4, thyroxine. TSH, thyroid-stimulating hormone.

**Table S5. Medication classes.**

| **Class** | **Agents** |
| --- | --- |
| ACE inhibitors | Lisinopril, enalapril, ramipril, benazepril, captopril, quinapril, fosinopril, and others |

| **Class** | **Agents** |
| --- | --- |
| Angiotensin receptor blockers | Losartan, valsartan, candesartan, irbesartan, telmisartan, olmesartan, and others |
| Angiotensin receptor–neprilysin inhibitor | Sacubitril–valsartan |
| SGLT2 inhibitors | Canagliflozin, dapagliflozin, empagliflozin, and others |
| Mineralocorticoid receptor antagonists | Spironolactone and eplerenone |
| Thiazide diuretics | Hydrochlorothiazide, chlorthalidone, indapamide, metolazone, and others |
| Loop diuretics | Furosemide, bumetanide, and torsemide |
| Epithelial sodium channel inhibitors | Amiloride and triamterene |
| Dihydropyridine calcium channel blockers | Amlodipine, nifedipine, and others |
| Non-dihydropyridine calcium channel blockers | Verapamil and diltiazem |
| Beta-blockers | Metoprolol, carvedilol, bisoprolol, nebivolol, atenolol, propranolol, and others |
| Other antiarrhythmics | Amiodarone, sotalol, dofetilide, and flecainide |
| Alpha-blockers | Terazosin, prazosin, and others |
| Statins | Atorvastatin, rosuvastatin, and others |
| Antiplatelet agents | Aspirin, clopidogrel, prasugrel, and ticagrelor |
| Vitamin K antagonist | Warfarin |
| Direct oral anticoagulants | Apixaban, rivaroxaban, dabigatran, and edoxaban |
| Transthyretin stabilizers | Tafamidis and acoramidis |
| Transthyretin silencer | Vutrisiran |
| Other transthyretin-directed agent | Diflunisal |

Sites search all medication orders and share those for the agents in this table. For each prescription, sites provide the medication and generic names, the RxNorm code where available, the order date, and the care setting. The ATTR-directed therapies that define ATTR-CM cases are tafamidis, acoramidis, and vutrisiran. Diflunisal is requested but is not part of the case definition because it is not approved for ATTR-CM. ACE, angiotensin-converting enzyme. ATTR-CM, transthyretin amyloid cardiomyopathy. SGLT2, sodium–glucose cotransporter 2.

**Table S6. Prespecified site diagnostics.** A site or modality that does not pass these checks is excluded from the pooled analysis until the problem is resolved. Checks of model performance lead only to a technical review, and no site is excluded because of low discrimination alone.

| Domain | Check | Description | Performed by |
| --- | --- | --- | --- |
| Model deployment | Preprocessing review | Five local ECGs and five local TTEs are preprocessed, and the cropped ECG images and preprocessed echocardiographic videos are reviewed to confirm that they were extracted correctly from the local storage format | Site |
| Model deployment | Reference studies | Five de-identified studies in the site's local format are scored at the site, and the scores must agree with the reference outputs from the coordinating centre | Site and coordinating centre |
| Model deployment | Individuals tested for amyloid first | The full AI-TTE pipeline is first run on individuals who underwent radionuclide scintigraphy, and a large deviation from the performance expected from prior validation prompts a technical review of preprocessing, file linkage, and labels before full-cohort inference | Site and coordinating centre |
| Model deployment | Inference completeness | The proportion of eligible studies that could not be scored is reported by modality and storage format | Coordinating centre |
| Model deployment | Score distributions | Score distributions are compared across sites, modalities, and storage formats | Coordinating centre |
| Phenotypic data | Source record review | The extracted records of approximately five participants are compared with the source record | Site |
| Phenotypic data | Conformance | Values follow the data specification in format, value set, and code system, and records link correctly across tables | Coordinating centre |
| Phenotypic data | Completeness | Missing values, missing or unlinked records, and participants without linked ECG, TTE, or clinical records are identified | Coordinating centre |
| Phenotypic data | Plausibility | Implausible values, such as laboratory results outside physiological ranges, events out of temporal order, such as encounters after death, and unexpected gaps in records over time are identified | Coordinating centre |
| Phenotypic data | Between-site comparison | Large differences between sites in demographics, covariate prevalence, testing rates, and outcome rates are reviewed with each site | Coordinating centre |

AI-TTE, artificial intelligence model applied to transthoracic echocardiograms. ECG, electrocardiogram. TTE, transthoracic echocardiogram.

**Table S7. Health systems participating in the TRACE-AI Research Network.**

| Health system | Location | Census region |
| --- | --- | --- |
| Yale New Haven Health (coordinating centre) | New Haven, CT | Northeast |
| Montefiore Einstein | Bronx, NY | Northeast |
| Mount Sinai Health System | New York, NY | Northeast |
| Henry Ford Health | Detroit, MI | Midwest |
| UChicago Medicine | Chicago, IL | Midwest |
| Houston Methodist | Houston, TX | South |
| UT Southwestern Medical Center | Dallas, TX | South |
| UVA Health | Charlottesville, VA | South |
| Providence | Portland, OR | West |
| UW Medicine | Seattle, WA | West |
| UCSF Health | San Francisco, CA | West |

All sites use the Epic EHR. Sites may contribute AI-ECG, AI-TTE, or both. AI-ECG, artificial intelligence model applied to electrocardiograms. AI-TTE, artificial intelligence model applied to transthoracic echocardiograms. EHR, electronic health record.

**Table S8. Phenotype, covariate, and outcome definitions.**

| Definition | Criteria | Source |
| --- | --- | --- |
| ATTR-CM (case) | Positive radionuclide scintigraphy or a qualifying prescription of an ATTR-directed therapy, as described in **Supplementary Methods, Classification of radionuclide scintigraphy reports** | Radionuclide scintigraphy results and reports, and medication records |
| No ATTR-CM (tested for amyloid, negative) | Negative radionuclide scintigraphy | Radionuclide scintigraphy results |
| Excluded from the population tested for amyloid | Equivocal radionuclide scintigraphy without ATTR-directed therapy, a diagnosis code for AL amyloidosis (ICD-10-CM E85.81), or laboratory evidence of a monoclonal protein | Radionuclide scintigraphy results and reports, medication records, diagnosis codes, and laboratory results |
| Not tested for amyloid | No radionuclide scintigraphy, no ATTR-directed therapy, and no amyloidosis diagnosis code (ICD-10-CM E85) before, or within 365 days after, the index date | Radionuclide scintigraphy results and reports, medication records, and diagnosis codes |
| Covariates | Heart failure, hypertension, type 2 diabetes mellitus, chronic kidney disease, ischaemic heart disease, and stroke, each defined by any diagnosis code before the index date | Diagnosis codes (**Supplementary Table S2**) |
| All-cause death | Death from any cause | Date of death recorded in the EHR |
| Heart failure hospitalization | Heart failure code (ICD-10-CM I11.0, I13.0, I13.2, or I50) recorded as the primary diagnosis of an inpatient encounter | Diagnosis codes with care setting and primary diagnosis flag |
| Cardiovascular hospitalization | Code for hypertension, heart failure, ischaemic heart disease, stroke, peripheral arterial disease, or cardiomyopathy (**Supplementary Table S2**) recorded as the primary diagnosis of an inpatient encounter | Diagnosis codes with care setting and primary diagnosis flag |
| Death within 30 days after cardiovascular inpatient or emergency care | Death within 30 days after an inpatient or emergency department encounter with a cardiovascular code, as defined for cardiovascular hospitalization, as the primary diagnosis | Date of death, and diagnosis codes with care setting and primary diagnosis flag |
| Diagnosis of ATTR-CM during follow-up | Positive radionuclide scintigraphy or first prescription of an ATTR-directed therapy more than 365 days after the index date, in the population not tested for amyloid | Radionuclide scintigraphy results and reports, and medication records |

ATTR-directed therapies are tafamidis, acoramidis, and vutrisiran. A vutrisiran prescription defines a case only if the participant has a diagnosis code for heart failure, cardiomyopathy, non-neuropathic heredofamilial amyloidosis, or wild-type ATTR amyloidosis (ICD-10-CM I50, I42, I43, E85.0, or E85.82), because vutrisiran is also approved for polyneuropathy of hereditary ATTR amyloidosis. Hospitalizations are identified from diagnosis records because the data request did not include admission records. Cardiovascular hospitalization and the 30-day death proxy are limited to the cardiovascular conditions on the requested code list, which does not include arrhythmias or valvular heart disease. Heart failure codes include I11.0, I13.0, and I13.2 because coding guidelines list these before I50 when heart failure occurs with hypertension. AL, immunoglobulin light chain. ATTR-CM, transthyretin amyloid cardiomyopathy. EHR, electronic health record. ICD-10-CM, International Classification of Diseases, Tenth Revision, Clinical Modification.

**Table S9. Index tests.**

| | **AI-ECG** | **AI-TTE** |
| --- | --- | --- |
| Input | 12-lead ECG as a raw signal, a PDF export, or a scanned or photographed image | TTE DICOM files |
| Preprocessing of signal inputs | Signals are plotted as a 12-lead image with a standard calibration of 10 mm/mV | Adapted from PanEcho. Pixels outside the ultrasound sector, including static text and identifiers, are masked using frame-to-frame motion, frames are cropped to the sector and resized to 256 × 256 pixels, and 16-frame clips of 224 × 224 pixels are sampled from each 2D greyscale or colour Doppler video of any view |
| Preprocessing of image and video inputs | A YOLOv8 object detection model confirms that the image contains an ECG, isolates and orients the tracing, and removes identifiers and borders, and the image is rescaled to 300 × 300 pixels | |
| Pretrained model | Biometric contrastive pretraining of an EfficientNet-B3 convolutional neural network on ECG images[6] | PanEcho, a 2D convolutional image encoder with a temporal transformer for multiple echocardiographic tasks, developed and validated on 1.2 million videos from 32,265 studies[7] |
| ATTR-CM model | The pretrained network fine-tuned for ATTR-CM[8] | A linear probe (a single linear layer) trained on the frozen 768-dimensional PanEcho embedding of each clip |
| Development data | Yale New Haven Health System, 28,174 ECGs from 11,291 patients (293 with ATTR-CM)[8] | Yale New Haven Health System, 3,797 TTE studies performed in the year before radionuclide scintigraphy in 1,208 individuals (245 with a positive scan) |
| Reference label | Positive radionuclide scintigraphy (grade 2 or higher) or treatment with an approved transthyretin stabilizer | Positive radionuclide scintigraphy |
| Output | Score per ECG | Score per clip, averaged per study |
| Operating threshold | 0.246. Prespecified, approximately 85% specificity in an internal set of individuals who underwent radionuclide scintigraphy. | 0.212. Prespecified, approximately 85% specificity in an internal validation set of individuals who underwent radionuclide scintigraphy. |
| Prior validation | Internal AUROC 0.84 in a temporally distinct cohort and external AUROCs 0.76–0.91 in five multinational and three screening cohorts[8] | Internal test set study-level AUROC 0.90 (95% CI 0.85–0.93) in 1,667 studies from 624 individuals (95 with a positive scan) |

AI-ECG, artificial intelligence model applied to electrocardiograms. AI-TTE, artificial intelligence model applied to transthoracic echocardiograms. ATTR-CM, transthyretin amyloid cardiomyopathy. AUROC, area under the receiver operating characteristic curve. CI, confidence interval. DICOM, Digital Imaging and Communications in Medicine. ECG, electrocardiogram. PDF, Portable Document Format. TTE, transthoracic echocardiogram.

### TRACE-AI RESEARCH NETWORK

The following investigators and staff contributed to the TRACE-AI study at the coordinating centre, at each participating health system, and at the sponsor.

#### Yale New Haven Health, New Haven, CT (coordinating centre)

Rohan Khera, MD, MS (Principal Investigator)

Bruno Batinica, MBChB (Investigator)

Evangelos K. Oikonomou, MD, DPhil (Investigator)

Philip M. Croon, MD (Investigator)

Sumukh Vasisht Shankar, MS (Data Scientist)

Andreas Coppi, PhD (Data Scientist)

Favour Olushola (Data Analyst)

Alejandra Hagewood (Data Analyst)

Caitlin Malicki, MPH (Executive Lead, Scientific Programs and Operations)

James Wallace, MPH (Project Coordinator)

#### Henry Ford Health, Detroit, MI

David E. Lanfear, MD, MS (Site Principal Investigator)

Bin Liu, PhD (Data Scientist)

Whitney Cabral, MS (Administrator)

Dean Rynkowski (Data Analyst)

Jordan Lyons, MS (Research Coordinator)

**Houston Methodist, Houston, TX**

Sadeer Al-Kindi, MD (Site Principal Investigator)

Adi Siddharth, MS (Data Scientist)

Mohammad Alkhaleefah, PhD (Data Scientist)

Budhaditya Bose, MS (Data Scientist)

**Montefiore Einstein, Bronx, NY**

Yogita Rochlani, MD (Site Principal Investigator)

Pavel Goriacko, PharmD, MPH (Co-Investigator and Data Scientist)

Adil Ahmed, MA (Data Scientist)

Boudewijn Aasman, BS (Data Scientist)

**Mount Sinai Health System, New York, NY**

Joshua M. Lampert, MD (Investigator)

Yuri Ahuja, MD, PhD (Investigator)

**Providence, Portland, OR**

Jenna E. Kay, MD (Site Principal Investigator)

Ty J. Gluckman, MD, MHA (Co-Investigator)

Christopher Butala, BS (Data Analyst)

Phil Robinson, MS (Data Engineer)

Jannate Ahmed, MD (Data Analyst)

**UChicago Medicine, Chicago, IL**

Nitasha Sarswat, MD (Site Principal Investigator)

Jeremy Slivnick, MD (Co-Investigator)

Ahmad Bearat (Data Analyst)

Danielle Landron (Clinical Research Data and Informatics Analyst)

Nick Gruszauskas, PhD (Director, Human Imaging Research Office)

**UCSF Health, San Francisco, CA**

Mandar Aras, MD, PhD (Site Principal Investigator)

Geoffrey H. Tison, MD, MPH (Co-Investigator)

**University of Virginia, Charlottesville, VA**

Kenneth C. Bilchick, MD, MS (Site Principal Investigator)

Derek J. Bivona, PhD (Data Scientist and Engineer)

**UT Southwestern Medical Center, Dallas, TX**

Justin L. Grodin, MD, MPH (Site Principal Investigator)

Jerah Marie Sanchez, MS (Clinical Research Assistant)

Courtnee Avery, MS (Clinical Research Assistant)

**UW Medicine, Seattle, WA**

Richard K. Cheng, MD, MSc (Site Principal Investigator)

Josh Lovseth, BS (Data Analyst)

Nick Anthony, MS (Data Scientist)

Derek Pierce (Data Scientist)

**BridgeBio Pharma, San Francisco, CA (sponsor)**

Jennifer Hodge, PhD (Vice President, Evidence Generation)

John Whang, MD (Chief Medical Affairs Officer)

Heather M. Alger, MPH, PhD (Senior Medical Director)

Erin E. Mathern, MBA, CMPP (Executive Director, Medical Publications and Scientific Communications)
